# Transport-protein interference as the leading candidate mechanism linking paraben exposure to papillary thyroid carcinoma

**DOI:** 10.64898/2026.12.04.26369661

**Authors:** Dong Cui, Xiang-Yu Ma, Jing-Bin Zhang, Yuan Kong, Hao Yu

## Abstract

Parabens are ubiquitous preservatives with endocrine-disrupting activity, yet their contribution to thyroid carcinogenesis is unexplored. We integrated network toxicology, machine learning, and multi-layer validation to test whether paraben exposure is biologically linked to papillary thyroid carcinoma (PTC). Paraben-interacting genes from the Comparative Toxicogenomics Database (1,693) intersected thyroid-cancer genes more often than chance (481 candidates, 1.3-fold, p = 1.6 × 10⁻¹¹), concentrating on nuclear-receptor signaling and cell-cycle control. A 117-algorithm benchmark on TCGA-THCA derived a random-survival-forest 21-gene signature (mean C-index 0.797; bootstrap-corrected 0.83) that stratified outcome in the combined cohort (HR 1.29, p = 2.0 × 10⁻²⁹; held-out test direction-consistent, p = 0.252), validated positively in GSE33630 (15/20 evaluable genes, FDR < 0.05; anaplastic-versus-normal AUC 0.978), and localized to thyrocytes and stromal cells, where scores tracked tumor differentiation (ρ = 0.44) beyond the proliferation module alone. At the population level, urinary parabens showed no association with self-reported thyroid problems (NHANES, n = 11,966), but inversely tracked serum total T4 (all four compounds, FDR < 0.01) and total T3 in a chain-length gradient, with essentially unchanged free T4 and TSH (n = 3,215)— a physiological pattern expected from transport redistribution rather than axis activation—and acute in-vitro exposure repressed rather than activated the signature, so the tumor program is not an acute exposure fingerprint. The strongest experimental anchor for a molecular initiating event is interference with thyroid-hormone transport proteins: butyl- and propylparaben bound transthyretin at AC50 2.26–5.01 µM and butylparaben inhibited thyroxine binding to thyroxine-binding globulin at 41.7 µM, whereas direct THRB binding remains computationally nominated (chain-length-ordered docking, −6.00 to −6.87 kcal/mol; re-docking RMSD 0.687 Å), with margins of exposure ≥10³ at the 95th population percentile. Interference with thyroid-hormone distribution, coupled to tumor dedifferentiation, thus emerges as a plausible, testable mechanism linking paraben exposure to PTC biology.

## 1. Introduction

Parabens—methyl-, ethyl-, propyl-, and butyl- esters of p-hydroxybenzoic acid—are the most widely used antimicrobial preservatives in cosmetics, personal care products, pharmaceuticals, and food (Cosmetic Ingredient Review, 2008; Guo and Kannan, 2013; Liao et al., 2013; Soni et al., 2001; Soni et al., 2005). Their near-universal use has translated into detectable urinary concentrations in the majority of the general population (Calafat et al., 2010; Ye et al., 2006). Because parabens possess weak estrogenic activity that increases with alkyl chain length (Byford et al., 2002; Okubo et al., 2001; Prusakiewicz et al., 2007; Pugazhendhi et al., 2005; Routledge et al., 1998; Vo et al., 2010), their long-term, low-dose endocrine effects have attracted sustained attention, most notably in breast cancer research (Darbre and Harvey, 2008; Darbre et al., 2004; Wan et al., 2022).

The thyroid gland is a recognized target of endocrine-disrupting chemicals (EDCs) (Gore et al., 2015; Vandenberg et al., 2012). Several classes of EDCs—including bisphenols, phthalates, and organophosphate flame retardants—have been implicated in altered thyroid hormone homeostasis (Meeker and Ferguson, 2011) and, more controversially, in thyroid cancer risk (Deziel et al., 2018). The incidence of papillary thyroid carcinoma (PTC) has risen steadily worldwide over the past four decades, a trend only partially explained by increased detection (Kitahara and Sosa, 2016; Miranda-Filho et al., 2021), and environmental exposures are hypothesized contributors (Gore et al., 2015; Wild, 2005). Whether parabens, which share structural features with other phenolic EDCs, participate in thyroid carcinogenesis is unresolved; human evidence has so far pointed mainly to altered thyroid hormone levels (Aker et al., 2016; Aker et al., 2018; Aker et al., 2019; Koeppe et al., 2013), and two recent studies extend this to structural thyroid outcomes—a case–control study in Chinese adults associated urinary paraben exposure with thyroid cancer and benign nodules (Wu et al., 2022), and urinary propylparaben has been linked to thyroid nodules and disturbed thyroid homeostasis (Zheng et al., 2025). The mechanistic basis of these epidemiological signals, however, remains unexplored.

Thyroid hormone signaling is central to thyrocyte differentiation. Loss of thyroid hormone receptor β (THRB) expression or function is a recurrent feature of thyroid tumor dedifferentiation (Bolf et al., 2020; Davidson et al., 2021), and the thyroid differentiation score (TDS) derived from the TCGA program provides a quantitative framework linking molecular state to clinical behavior (Cancer Genome Atlas Research Network, 2014). An exposure that interferes with THR signaling could therefore, in principle, push thyrocytes toward a less differentiated, more proliferative phenotype.

Network toxicology, which integrates chemical–gene interaction databases with disease genomics, offers a hypothesis-generating framework to prioritize mechanistic links between environmental chemicals and cancer (Guo et al., 2025; Huang, 2023). Coupled with large-scale machine-learning model benchmarking—recently formalized in 117-algorithm-combination frameworks such as Mime (Liu et al., 2024)—this strategy has been used to build robust prognostic signatures for several exposure–cancer pairs. Here, we apply this integrated paradigm to parabens and PTC, framing the inquiry around two competing, falsifiable hypotheses for the molecular initiating event: direct antagonism of thyroid hormone receptor β (THRB), whose loss is a recognized driver of thyrocyte dedifferentiation, versus interference with the extracellular distribution of thyroid hormone through its transport proteins transthyretin (TTR) and thyroxine-binding globulin (TBG). The hypotheses predict distinct evidence signatures: receptor antagonism implies high-affinity paraben binding in the THRB ligand pocket and tumor-promoting transcriptional responses, whereas transport disruption implies preferential binding to distributor proteins at concentrations below receptor-active levels. We therefore (i) map the paraben target landscape onto thyroid cancer genomics, (ii) delineate mechanism axes by network and enrichment analysis, (iii) derive and externally test a 21-gene prognostic signature, (iv) localize the signature at single-cell resolution and couple it to tumor differentiation, and (v) confront both hypotheses with structural, experimental-bioactivity, in-vitro-perturbation, and population-level evidence.

## 2. Materials and Methods

### 2.1 Paraben target collection

Chemical–gene interactions for methylparaben, ethylparaben, propylparaben, and butylparaben were downloaded from the Comparative Toxicogenomics Database (CTD, http://ctdbase.org; accessed December 2026) batch report files. Interactions supported by at least one PubMed-referenced study were retained, yielding 929, 720, 133, and 107 unique human gene targets respectively, and 1,693 genes in the union set (Davis et al., 2021). Enrichment of the overlap relative to chance was assessed with a hypergeometric test (background: 20,000 genes) and with 20,000 permutations of equally sized random gene sets sampled from the same background.

### 2.2 Thyroid cancer genes and TCGA-THCA differential expression

Thyroid-cancer-associated genes (n = 4,364) were compiled from CTD disease–gene records for ‘Thyroid Neoplasms’ (inference score ≥ 30) and ‘Thyroid Carcinoma, Papillary’ (any direct evidence). TCGA-THCA level-3 gene expression (UCSC Xena HiSeqV2 (Goldman et al., 2020)) and clinical data were used; tumors (n = 505) versus adjacent normal thyroid (n = 59) were compared gene-wise by Welch’s t-test with Benjamini–Hochberg correction (Benjamini and Hochberg, 1995), defining differentially expressed genes (DEGs) at |log2 fold-change| ≥ 1 and FDR < 0.05 (n = 2,609). The intersection of paraben targets and thyroid cancer genes yielded 481 candidates, of which 454 had available expression in TCGA-THCA; 104 genes overlapped all three layers.

### 2.3 PPI network and functional enrichment

The 481-gene candidate set was submitted to the STRING API (Homo sapiens, confidence ≥ 0.400) for protein–protein interaction (PPI) network construction; functional enrichment (GO, KEGG, Reactome, InterPro) was performed with clusterProfiler (Wu et al., 2021; Yu et al., 2012). Network topology (degree, betweenness) was computed from the STRING interaction table (Szklarczyk et al., 2023).

### 2.4 Machine-learning prognostic modeling

Progression-free interval (PFI) was defined as time to new tumor event or death (Liu et al., 2018). Patients with PFI information (n = 504) were split 7:3, stratified by event status (random seed 42), into training (n = 352; 36 events) and test (n = 152; 16 events) sets. The Mime framework (Liu et al., 2024) was used to benchmark 117 algorithm combinations (RSF, Lasso, elastic net, stepwise Cox, CoxBoost, GBM, plsRcox, SuperPC, survival-SVM, BART) after univariate Cox prescreening within the training set only (p < 0.05; 27 of 454 genes retained). Models were ranked by mean C-index across cohorts. Because the Windows build of the gbm package is unstable for Cox models, gradient boosting was re-implemented with an equivalent XGBoost Cox booster (Chen and Guestrin, 2016) through a subprocess shim, leaving all other algorithms native. Random survival forest variable importance (VIMP; randomForestSRC v3.10.0, nodesize = 5) identified hub genes (Ishwaran et al., 2008).

### 2.5 Risk score evaluation

The risk score (RS) from the optimal model was dichotomized by maximally selected rank statistics (Hothorn and Lausen, 2003); the cutoff was derived on the training set and applied unchanged to the test set. Kaplan–Meier curves with log-rank tests, time-dependent ROC (1/3/5-year) (Blanche et al., 2013), univariate and multivariable Cox regression (adjusting for age, sex, and dichotomized stage), a nomogram, and bootstrap (B = 200) calibration were computed in R (survival, survminer, timeROC, rms). Hazard ratios are reported per standard deviation (per SD) of the risk score in addition to per raw unit. Proportional-hazards assumptions were assessed with Schoenfeld residuals. Multivariable Cox models were refit separately within the training and held-out test partitions to obtain split-specific adjusted estimates. Internal validity of the signature C-index was assessed by bootstrap optimism correction (B = 200 refits of the final RSF with the 21-gene set held fixed; simple, .632 and .632+ estimators).

Competitive checks of the candidate set. To test whether prognostic signal in the candidate set could arise generically from cancer-related genes, three complementary checks were performed in TCGA-THCA. First, variance-standardized univariate Cox score tests (score divided by its information; equivalent to log-rank tests for a single covariate) for PFI were computed genome-wide across 20,134 expressed genes, and the 454 paraben-target genes were compared with the remaining background using Fisher’s exact tests at raw p < 0.05 and Benjamini–Hochberg q < 0.1, a Wilcoxon rank-sum test on −log10(p), and a Kolmogorov–Smirnov test of the p-value distributions. Second, an outcome-free score—the mean of z-scored expression across all 454 candidate genes, involving no outcome-based gene selection—was related to PFI by Cox regression in the training and test cohorts separately. Third, 1,000 random sets of 454 genes were sampled from the expressed genome, and for each set the outcome-free score’s score-test p-value in the training cohort was recomputed to build a permutation null; the real candidate set was then located within that distribution.

### 2.6 External and single-cell validation

GSE33630 (Dom et al., 2012) (Affymetrix U133 Plus 2.0; 45 normal, 49 PTC, 11 anaplastic thyroid carcinoma [ATC]) and GSE151179 (Colombo et al., 2020) (Clariom S; 39 PTC and 13 matched normal, annotated for radioiodine response) served as external validation sets; Clariom S probes were annotated to gene symbols with clariomshumantranscriptcluster.db, and radioiodine-response analyses were restricted to primary tumors. Signature scores were defined as the mean of hub-gene expression z-scored within each dataset. Single-cell analysis used the processed expression matrix and author-provided cell-type annotations of GSE184362 (Pu et al., 2021) (196,204 cells from 23 samples). Per-cell signature scores were compared across annotated cell types (Kruskal–Wallis), between tumor and adjacent-normal thyrocytes (Mann–Whitney U), and correlated with TDS (Cancer Genome Atlas Research Network, 2014; Tomás et al., 2012) at sample level (Spearman); gene-level thyrocyte enrichment was tested by Mann–Whitney U with Benjamini–Hochberg correction. Single-cell statistics were computed in Python (pandas, SciPy). Proliferation-module (CENPF, TOP2A, CCNA2, KIF11, CDK1) and thyroid-identity-module (THRB, MCCC2, FASN, SQLE, CALM2) scores were computed per sample as the mean of z-scored gene expression and were compared across GSE33630 groups with Kruskal–Wallis tests and evaluated in TCGA-THCA with covariate-adjusted Cox models. Single-cell epithelial comparisons were additionally summarized at the sample level (pseudobulk medians) and tested with the two-sided Mann–Whitney U test; cell-level effect sizes are reported as Cohen’s d. Robustness of the TDS correlation was assessed by excluding the single most differentiated sample.

### 2.7 Molecular docking

Crystal structures of THRB ligand-binding domain (Ye et al., 2003; Wagner et al., 1995) (PDB 1NAX, co-crystallized with the TRβ-selective ligand IH5), CDK1 (4Y72, ATP-site inhibitor), TOP2A (5GWK, etoposide site), and FASN (2VZ9) were prepared with Meeko (Santos-Martins et al., 2025); boxes (20–22.5 Å) were centered on the co-crystallized ligand pockets. Three-dimensional conformers of the four parabens (PubChem CIDs 7456, 8434, 7175, 7184) were docked with AutoDock Vina 1.2.5 (Eberhardt et al., 2021); the best pose affinity was recorded. Docking reliability was assessed by re-docking the co-crystallized ligand IH5 into 1NAX (exhaustiveness 32) and computing the heavy-atom RMSD between the top-ranked pose and the crystallographic pose after Kabsch superposition (Kabsch, 1976); the endogenous hormone T3 (liothyronine, CID 5920) was docked as a positive control. Thyroxine-binding globulin (TBG; PDB 2CEO, co-crystallized with thyroxine) and transthyretin (TTR; PDB 2ROX) were additionally docked; both structures contain two thyroxine sites, and boxes were centered per site. Re-docking of thyroxine validated the TBG protocol (RMSD 1.01 and 1.06 Å for the two sites) but not the TTR protocol (RMSD 2.19 and 4.87 Å); TTR docking results are therefore reported descriptively only, and transthyretin binding is supported chiefly by ToxCast records and spectroscopic evidence (Li et al., 2025).

### 2.8 ToxCast/Tox21 experimental bioactivity

Experimental high-throughput screening results for the four parabens were extracted from PubChem BioAssay records (dominated by the EPA ToxCast and Tox21 programs (Judson et al., 2010; Richard et al., 2016)) via PUG-REST (Kim et al., 2023). Assays interrogating the thyroid axis (thyroid hormone receptor transactivation, TSH receptor, thyroid peroxidase, sodium–iodide symporter, thyroxine-binding globulin [TBG], transthyretin [TTR]) and estrogen-receptor pathways were tabulated with activity calls and AC50 values.

### 2.9 In-vitro perturbation validation (GSE309098)

Publicly available TempO-Seq data (Gene Expression Omnibus, 2025; Yeakley et al., 2017) (GSE309098; 684 samples across MCF7, A549, HepG2 and iCell cardiomyocytes) were used to test whether paraben exposure perturbs the 21-gene signature in vitro. Counts were aggregated to gene symbols, CPM-normalized and log2-transformed. In MCF7 cells treated with isopropylparaben (1, 100, 500 µM, 6 h; 4 replicates per dose), hub-gene expression was compared against plate-matched DMSO vehicle controls (n = 5) by Welch’s t-test with Benjamini–Hochberg correction; the composite signature score (mean of z-scored hub genes) was compared in the same way.

### 2.10 Population-level epidemiological validation (NHANES)

Seven NHANES cycles (2005–2018) (Johnson et al., 2013) with urinary paraben measurements (Environmental Phenols & Parabens files) were merged. Adults aged ≥ 20 years with a valid answer to ‘ever told you had a thyroid problem’ (MCQ160M) and complete covariates were analyzed (n = 11,966; 1,163 cases). Urinary methyl-, ethyl-, propyl- and butylparaben concentrations below the limit of detection (LOD) were imputed as LOD/√2 and log10-transformed. Survey-weighted logistic regression (R survey package (Lumley, 2004); subsample weights divided by the number of pooled cycles, Taylor-linearized variance with strata/PSU) related each paraben to self-reported thyroid problems, adjusting for age, sex and race/ethnicity (Model 1) and additionally body mass index and urinary creatinine (Barr et al., 2005) (Model 2); Benjamini–Hochberg correction was applied across the four exposures. Weighted-quartile analyses (Q4 versus Q1) were performed as a sensitivity check.

### 2.11 Exposure-margin estimation

To place assay potencies in an exposure context, NHANES urinary concentrations were converted to estimated free-plasma concentrations using the PBPK-derived urine-to-plasma ratios reported in the amended Cosmetic Ingredient Review safety assessment for the 95th-percentile U.S. exposure of 2009–2010 (60-kg female anchor) (Cosmetic Ingredient Review, 2019), assuming linear kinetics. Estimated daily intakes were cross-checked with compound-specific urinary excretion fractions (methylparaben 17.4%, n-butylparaben 5.6% (Moos et al., 2016); propylparaben 8.6% (Shin et al., 2019); no compound-specific urinary excretion fraction has been reported for ethylparaben, which is therefore included in the assay-potency series but not in the intake cross-check) and a 2-L daily urine volume for a 70-kg adult. Margins of exposure (MoE) were computed as AC50 divided by the estimated free-plasma concentration at the cohort median and 95th percentile.

### 2.12 Survival endpoints and diagnostics

In addition to PFI, overall survival (OS) and disease-specific survival (DSS) were taken from the curated PanCancer Atlas survival supplement (Liu et al., 2018). Cox models were fitted for each endpoint with the same covariate set; proportional-hazards assumptions were examined with Schoenfeld residuals, and a time-dependent coefficient with a log-time interaction was fitted for the risk score.

### 2.13 Network proximity analysis

Network proximity of the 21 signature genes to the 481-gene targetome was quantified in the STRING network (v12, score ≥ 700 edges) (Szklarczyk et al., 2023). Because bulk download of the full STRING network was unavailable, the graph was approximated by the one-hop partner shells of both gene sets retrieved through the STRING API; distances were coded as 1 (direct edge), 2 (shared partner) or capped at 3. The mean minimum distance of the signature to the targetome was compared with 1,000 degree-matched random 21-gene sets drawn from the 20,134-gene TCGA expression universe, yielding an empirical p-value and a z-score.

### 2.14 Serum thyroid hormones (NHANES)

Serum total T4, total T3, free T4 and TSH (NHANES laboratory component THYROD) were analyzed for the 2007–2008 and 2011–2012 cycles; the 2009–2010 cycle was excluded because parabens and thyroid hormones were measured in disjoint subsamples. Survey-weighted linear models regressed each hormone on log10 urinary parabens, adjusting for age, sex, race, body-mass index, log urinary creatinine and cycle (n = 3,215; strata, primary sampling units and laboratory subsample weights). Benjamini–Hochberg correction was applied across the hormone × paraben combinations.

### 2.15 BRAF stratification

BRAF mutation calls for the TCGA-THCA PanCancer Atlas cohort were obtained from cBioPortal (Cerami et al., 2012; Gao et al., 2013); 284 of 490 sequenced tumors carried V600E. The risk score was compared between V600E-positive and wild-type tumors (Wilcoxon test), and stratified covariate-adjusted Cox models with an RS × BRAF interaction term tested whether the prognostic effect differs by mutation status.

### 2.16 Protein-layer validation (RPPA)

Because CPTAC has no papillary-thyroid-carcinoma proteome cohort, protein-level evidence was taken from TCGA reverse-phase protein array (RPPA) data via cBioPortal (367 samples). Five of the 21 signature genes (CDK1, COL6A1, FASN, RPS6, TFRC) were covered. Protein–mRNA concordance was assessed by Spearman correlation, and univariable and joint Cox models evaluated protein abundance and the risk score against PFI.

### 2.17 Immune and stromal deconvolution

Immune and stromal composition was estimated from bulk expression using MCP-counter marker genes (Becht et al., 2016; ten populations), scored as the mean log2 expression of the official marker sets. Population scores were correlated with the risk score (Spearman) and added jointly to the covariate-adjusted Cox model to test whether cellular composition confounds the signature.

### 2.18 THRB promoter methylation

THRB-region 450K methylation probes (hg38 chr3:24,117,153–24,497,256, including a 1.5-kb promoter flank downstream of the minus-strand transcription start site; 48 probes, 43 measured) were extracted from the TCGA-THCA HumanMethylation450 matrix (UCSC Xena) using probe positions from the InfiniumAnnotation HM450 manifest. Probe-level beta values were correlated with THRB expression (Spearman) and compared between tumors and adjacent normal tissue (Mann–Whitney).

### 2.19 Target-set sensitivity and power analysis

Target-set sensitivity was assessed by expanding the CTD-derived targetome with curated ChEMBL bioactivity records for the four parabens (Gaulton et al., 2017) and re-checking the intersection with TCGA-THCA differentially expressed genes and the signature membership. Post-hoc power for the NHANES outcome analysis was computed from the observed exposure variance and event rate (80% power, α = 0.05, minimum detectable odds ratio per log10-unit), and E-values were computed for the observed null associations (VanderWeele and Ding, 2017). ChEMBL targets from non-human species were mapped to gene symbols through component synonyms, treating orthologous gene names as equivalent across species.

### 2.20 Software and statistics

Unless otherwise stated, analyses were performed in R 4.5.3 (survival, survminer, timeROC, rms, randomForestSRC 3.10.0, Mime1) and Python 3 (pandas, NumPy, SciPy, scikit-learn). All tests were two-sided; p < 0.05 or FDR < 0.05 (Benjamini–Hochberg) was considered statistically significant.

## 3. Results

### 3.1 The paraben–thyroid cancer target landscape

Intersecting 1,693 paraben-interacting genes with 4,364 thyroid-cancer-associated genes yielded 481 shared targets (Figure 1B), of which 104 were also differentially expressed in TCGA-THCA (2,609 DEGs). The 481-gene set is enriched for nuclear receptors (THRA, THRB, ESR1, ESR2), iodide-handling machinery (SLC5A5), and matrix/proliferation effectors (TIMP1, FN1, SERPINE1, CCND1), providing, to our knowledge, the first systematic evidence that paraben-interacting proteins concentrate on thyroid-relevant pathways. The overlap exceeded chance expectation under a 20,000-gene background (expected 369 genes; observed 481; fold 1.30; hypergeometric p = 1.6 × 10⁻¹¹; permutation p < 5 × 10⁻⁵).

**Figure 1.**
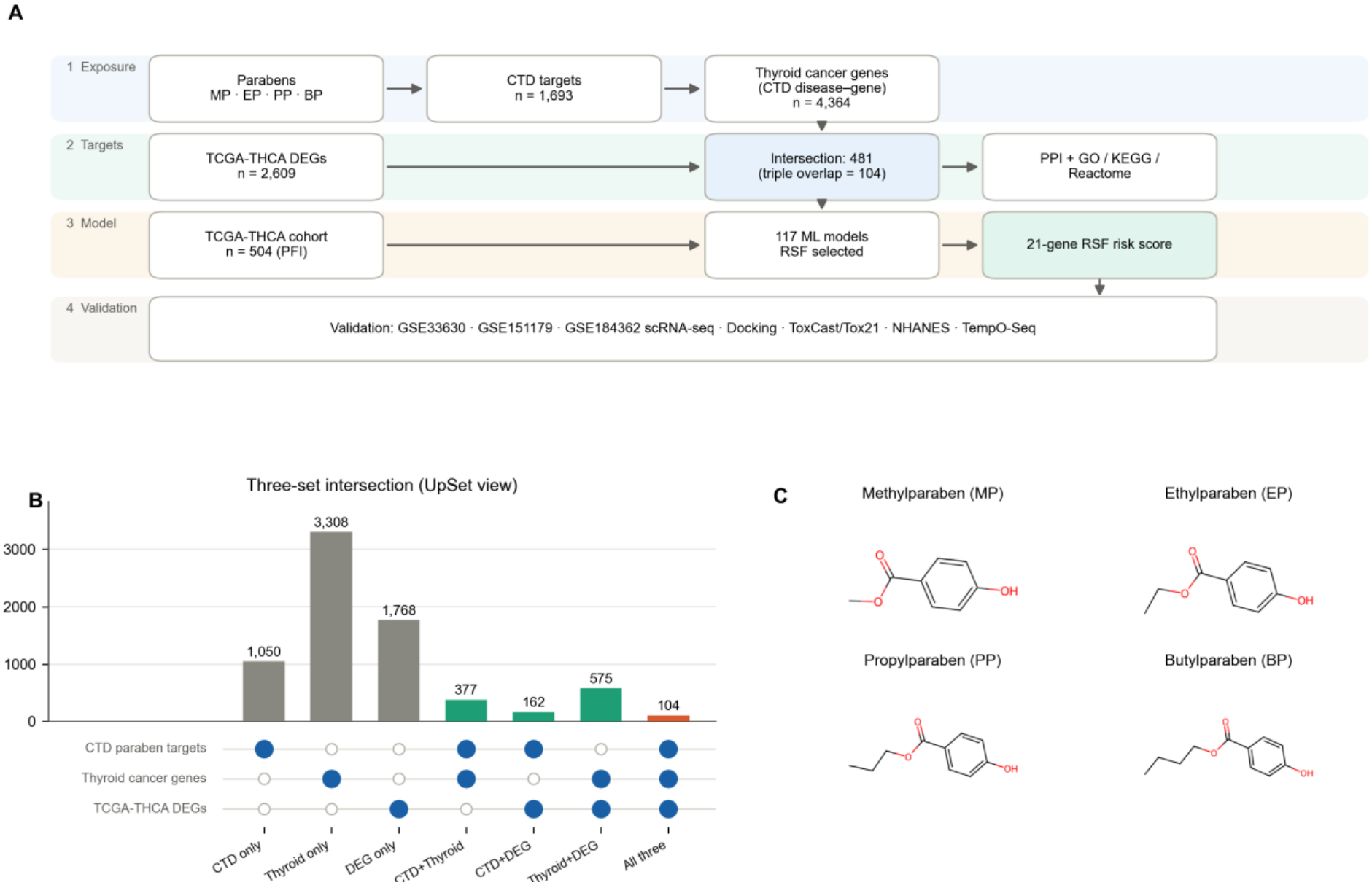
Study workflow (A), three-layer intersection of paraben targets, thyroid-cancer genes and TCGA-THCA DEGs (481 candidates, 104 in all three layers) (B), and chemical structures of the four parabens (C).

### 3.2 Network topology and mechanism axes

The STRING network of the candidate set (454 expressed nodes; 6,780 edges) was dominated by canonical cancer hubs (TP53, AKT1, TNF, MYC, TGFB1, BCL2, CASP3) and by ESR1 (degree 106) (Figure 2A). Enrichment converged on four coherent axes (Figure 2B, 2C): (i) thyroid-specific processes, including the KEGG ‘Thyroid cancer’ entry (FDR = 2.6 × 10⁻¹⁰) and thyroid hormone signaling (FDR = 1.4 × 10⁻⁶); (ii) estrogen signaling (FDR = 4.8 × 10⁻⁶), consistent with the estrogenicity of parabens (Byford et al., 2002; Okubo et al., 2001; Routledge et al., 1998); (iii) apoptosis and cell-cycle control; and (iv) IL-4/IL-13-centered inflammation and lipid metabolism. Nuclear-receptor ligand-binding domains were the top enriched protein family (InterPro). The complete enrichment table is provided in Supplementary Table S18.

**Figure 2.**
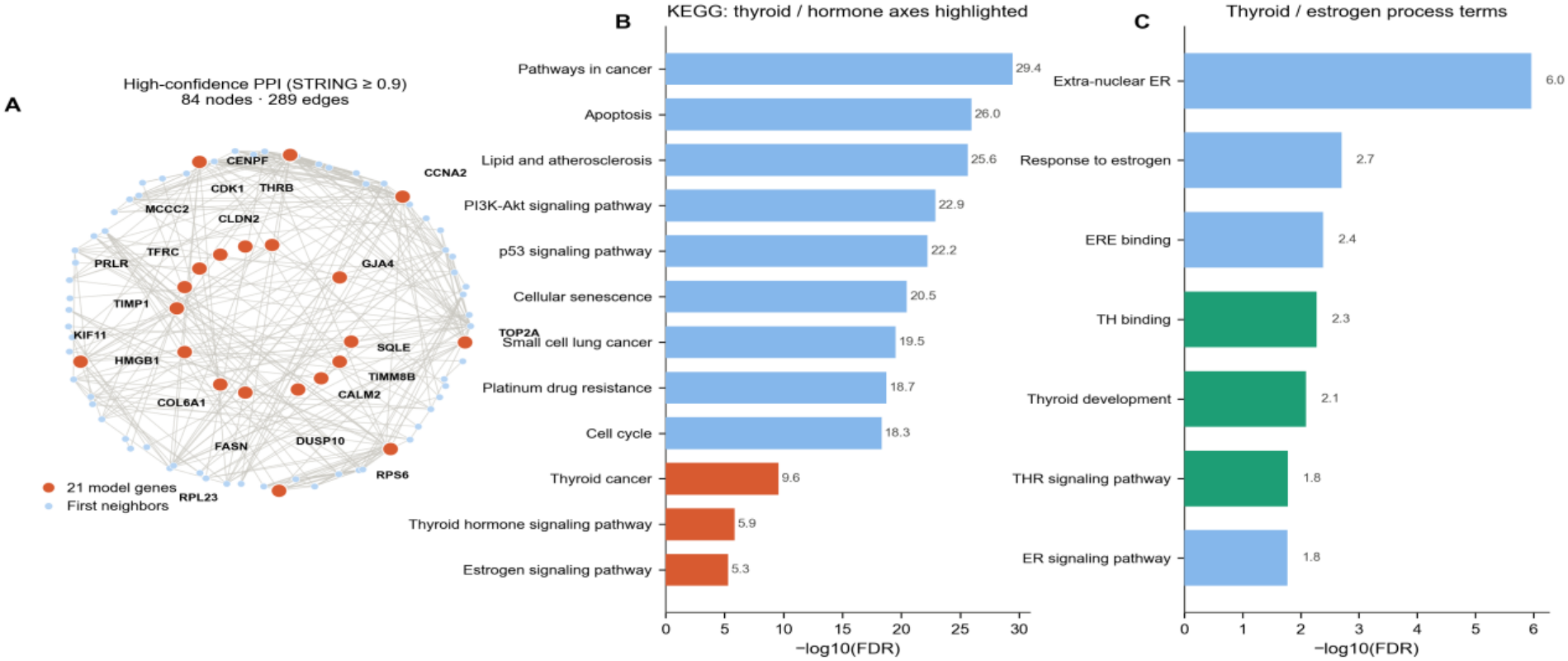
PPI network backbone with the 21 signature genes highlighted (A); KEGG pathways (B) and STRING process terms for the thyroid and estrogen axes (C), shown as horizontal bars of −log10(FDR) with key terms highlighted.

### 3.3 A 21-gene prognostic signature from 117 model combinations

Univariate Cox screening retained 27 of 454 candidates. Across 117 benchmarked algorithms, the random survival forest achieved the best mean C-index (0.797; training 0.980, test 0.614; Figure 3A, 3B). Twenty-one genes had positive VIMP and constitute the paraben-target-enriched PTC signature: CENPF, TOP2A, GJA4, CCNA2, KIF11, THRB, CLDN2, MCCC2, TFRC, PRLR, TIMP1, RPL23, HMGB1, CDK1, COL6A1, FASN, RPS6, DUSP10, CALM2, TIMM8B, and SQLE (Figure 3C, Table 1; all 117 model combinations: Supplementary Table S2; VIMP ranking: Supplementary Table S3). The signature is biologically bipartite: a proliferation module (CENPF, TOP2A, CCNA2, KIF11, CDK1) and a thyroid-identity/metabolic module (THRB, MCCC2, FASN, SQLE, CALM2). We emphasize that the signature was trained on tumor outcome; exposure information enters only through the upstream target intersection, and we therefore refer to it as a paraben-target-enriched tumor program.

**Figure 3.**
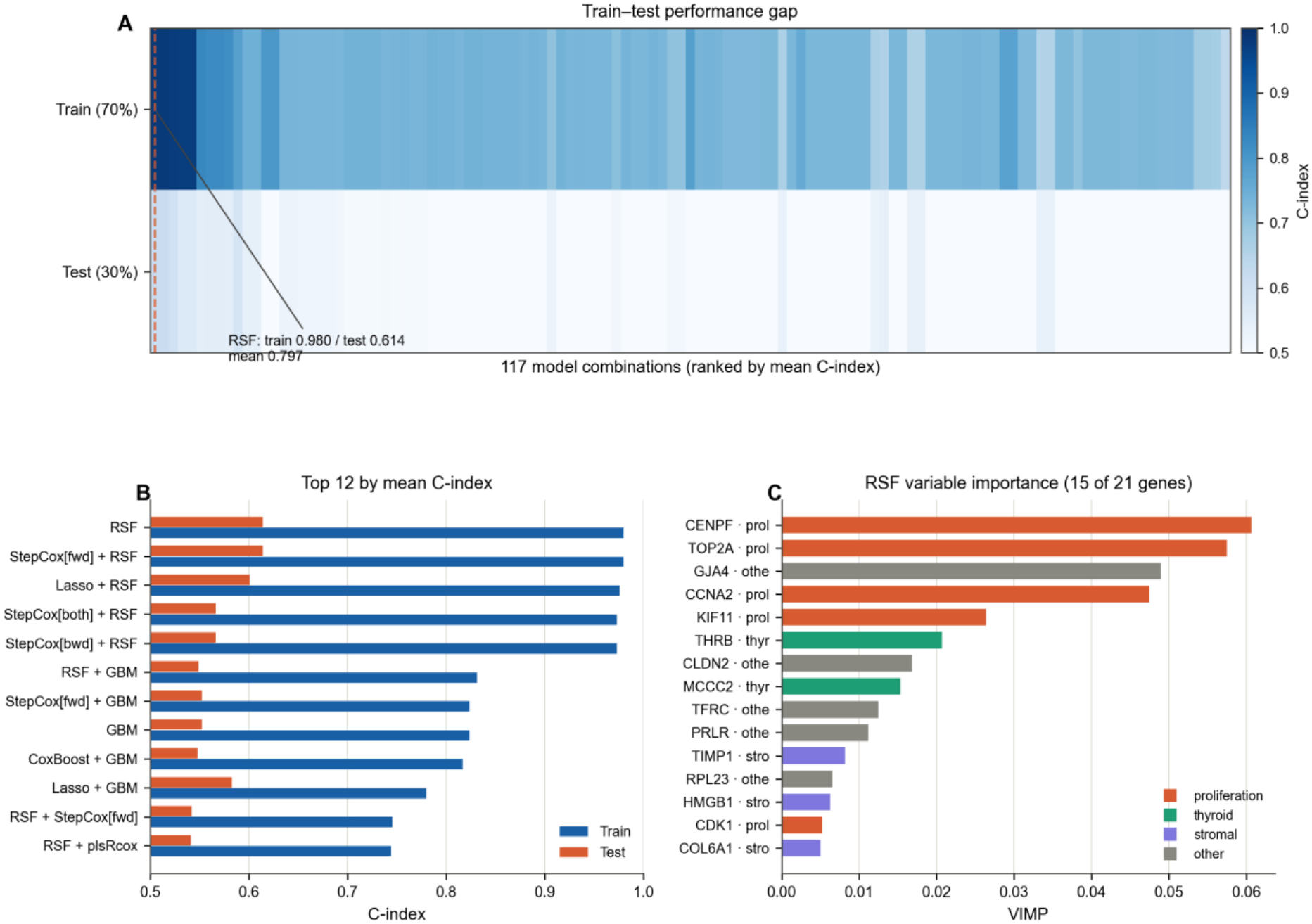
C-index of 117 machine-learning combinations in training and test cohorts (A); top 12 models by mean C-index (B); RSF variable importance of the top 15 signature genes (C).

**Table 1.** The 21-gene paraben-target-enriched PTC signature ranked by RSF variable importance (VIMP).

| Gene | VIMP | Module |
|---|---|---|
| CENPF | 0.0607 | Proliferation |
| TOP2A | 0.0575 | Proliferation |
| GJA4 | 0.0490 | Other |
| CCNA2 | 0.0475 | Proliferation |
| KIF11 | 0.0264 | Proliferation |
| THRB | 0.0207 | Thyroid identity/metabolism |
| CLDN2 | 0.0168 | Other |
| MCCC2 | 0.0154 | Thyroid identity/metabolism |
| TFRC | 0.0125 | Other |
| PRLR | 0.0112 | Other |
| TIMP1 | 0.0082 | Other |
| RPL23 | 0.0065 | Other |
| HMGB1 | 0.0063 | Other |
| CDK1 | 0.0052 | Proliferation |
| COL6A1 | 0.0050 | Other |
| FASN | 0.0045 | Thyroid identity/metabolism |
| RPS6 | 0.0038 | Other |
| DUSP10 | 0.0036 | Other |
| CALM2 | 0.0016 | Thyroid identity/metabolism |
| TIMM8B | 0.0016 | Other |
| SQLE | 0.0015 | Thyroid identity/metabolism |

### 3.4 Prognostic performance of the risk score

#### Competitive checks against generic prognostic signal

Genome-wide competitive checks tested whether the candidate set carries prognostic information generically (Supplementary Figure S1 and Table S23). With variance-standardized univariate Cox score tests, only 32 of 454 paraben targets (7.0%) had PFI score p < 0.05 versus 1,144 of 19,680 background genes (5.8%; Fisher OR 1.23, p = 0.265); no target gene reached BH q < 0.1 (0/454 versus 16/19,680 background genes, Fisher p = 1.0), and the p-value distributions did not differ (Wilcoxon p = 0.112; Kolmogorov–Smirnov p = 0.088). The outcome-free z-mean score of all 454 genes was likewise unrelated to PFI in either cohort (train HR 1.24 per SD, p = 0.81; test HR 0.23, p = 0.21; combined HR 0.71, p = 0.63), and across 1,000 random 454-gene sets the real set’s score p-value (0.81) lay at the 54th percentile of the permutation null. The candidate set therefore shows at most a non-significant directional excess of individually prognostic genes and no free-standing aggregate signal: the prognostic content of the 21-gene signature is conferred by outcome-guided screening rather than inherited from the set as a whole.

The RSF risk score stratified PFI in the combined cohort (log-rank p = 4.1 × 10⁻⁶²; Figure 4) and in the training set (p = 1.3 × 10⁻⁸⁴); in the smaller test set the same trend did not reach significance (p = 0.252), consistent with the low event count (16 PFI events). Time-dependent AUCs were 0.986/0.993/0.989 (training) and 0.657/0.541/0.733 (test) at 1/3/5 years; the dip below 0.5 at 3 years reflects the sparse mid-interval events in the small test set rather than a systematic inversion of the score. In the combined cohort the score was prognostic independently of age, sex, and stage (multivariable HR 1.29 per RS unit, 95% CI 1.24–1.35, p = 2.0 × 10⁻²⁹; equivalently HR 2.69 per SD, 95% CI 2.27–3.19; Table 3); none of the clinical covariates reached significance. Refit within each data partition, the association was strong in the training set (HR 4.75 per SD, 95% CI 3.53–6.39, p = 9.4 × 10⁻²⁵) but did not reach significance in the smaller held-out test set (HR 1.23 per SD, 95% CI 0.76–2.00, p = 0.39), in line with its low event count. Schoenfeld residual tests supported the proportional-hazards assumption for the risk score (p = 0.34) but indicated non-proportionality for age (p = 0.003); adjusted effects are therefore interpreted as averages over the follow-up period. A nomogram integrating RS, age, and stage showed adequate bootstrap calibration at 3 and 5 years. Per-patient risk scores are provided in Supplementary Table S4. Bootstrap optimism correction of the signature C-index (B = 200, gene set fixed) yielded .632 and .632+ estimates of 0.88 and 0.83 (apparent 0.93; bootstrap transfer mean 0.85; Supplementary Table S21), indicating substantial but incomplete optimism in the training estimate. The training C-index of 0.980 reported in Section 3.3 is the RSF’s in-sample performance within the Mime benchmark, whereas the apparent 0.93 is obtained by refitting the full pipeline in bootstrap resamples; the two estimators are not directly comparable.

**Figure 4.**
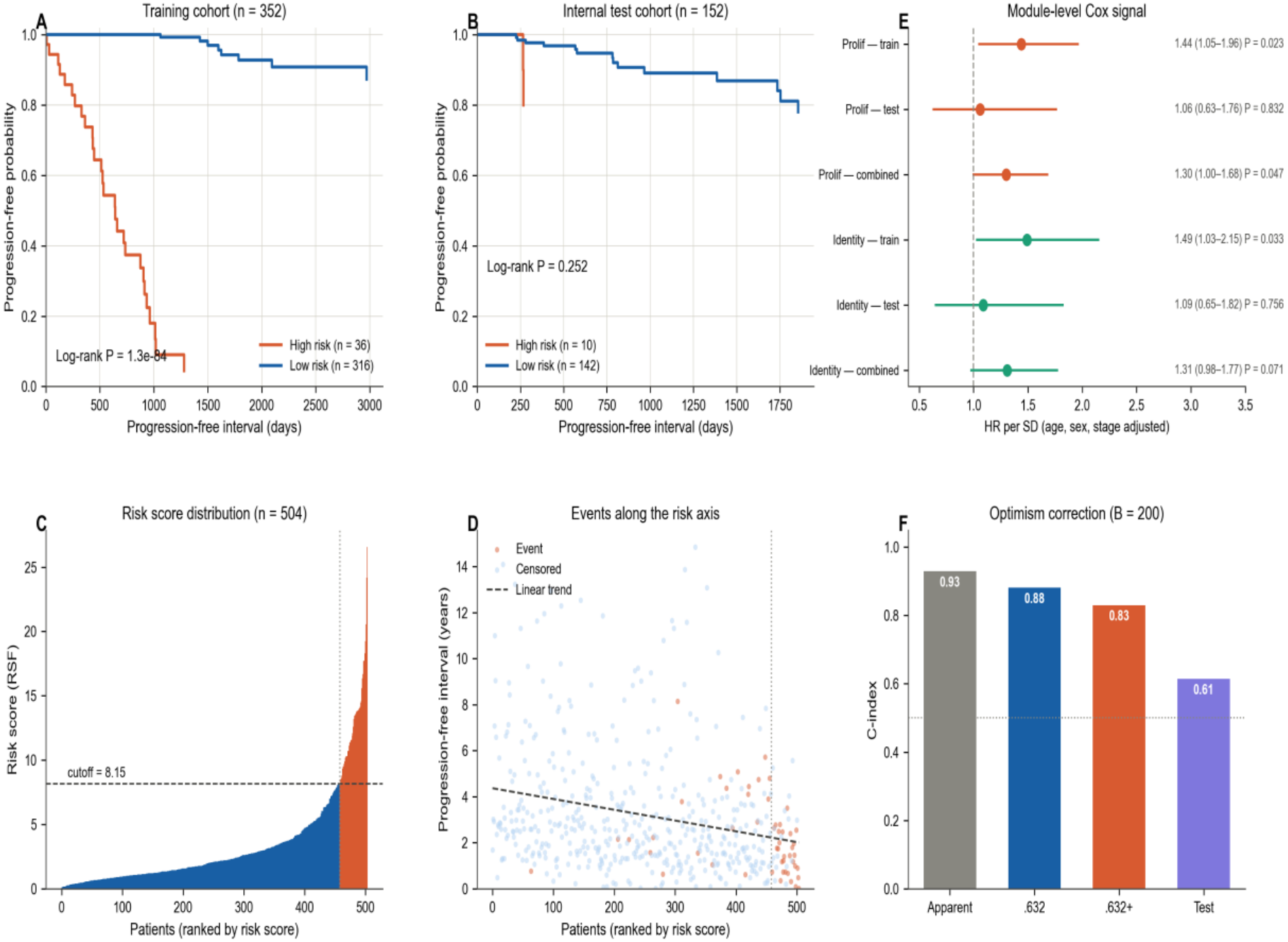
Kaplan–Meier PFI curves in training (A) and test (B) cohorts; risk-score distribution (C) and PFI event scatter (D); module-level covariate-adjusted Cox effects for the proliferation and identity modules (E); bootstrap optimism correction of the signature C-index (F).

### 3.5 External validation

In GSE33630, 15 of the 20 signature genes evaluable on the array were differentially expressed between PTC and normal thyroid at FDR < 0.05, with direction-consistent effects: TIMP1 (AUC 0.935), GJA4 (0.949), and CLDN2 (0.893) were up-regulated, whereas THRB was markedly down-regulated (AUC 0.196). The composite signature separated ATC from normal thyroid with an AUC of 0.978, supporting its relation to dedifferentiation (Figure 5; full statistics: Supplementary Table S5). In GSE151179, the signature did not distinguish radioiodine-refractory from avid primary tumors; this analysis is limited by the small avid group (4 versus 13 samples; Mann–Whitney p = 0.624) and is reported as exploratory (Supplementary Table S6).

**Figure 5.**
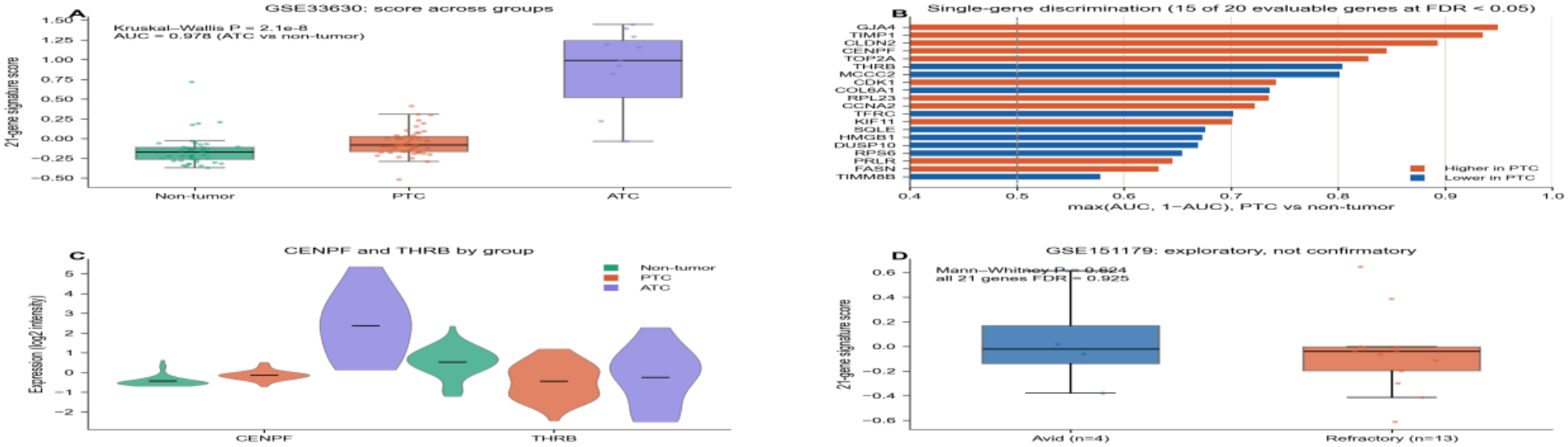
External validation in GSE33630: signature score across normal, PTC and ATC (A); single-gene AUCs for PTC versus normal (20 genes evaluable on the array, 15 at FDR < 0.05) (B); CENPF and THRB expression across the dedifferentiation gradient (C); signature score in radioiodine-avid versus refractory primary tumors in GSE151179 (4 versus 13; exploratory) (D).

Scoring the two constituent modules separately resolved these composite-level patterns (Supplementary Table S17). The proliferation module (CENPF, TOP2A, CCNA2, KIF11, CDK1) increased sharply with dedifferentiation in GSE33630 (mean z: normal −0.33, PTC −0.17, ATC +2.13; Kruskal–Wallis p = 1.0 × 10⁻¹⁰), whereas the thyroid-identity module (THRB, MCCC2, FASN, SQLE, CALM2) was lower in PTC than in patient-matched normal thyroid (Δ = −0.43, p = 6.6 × 10⁻⁷, Cohen’s d = −1.10) but partially recovered in ATC (Kruskal–Wallis p = 1.6 × 10⁻⁶). In TCGA-THCA, both modules carried independent prognostic signal in the training set after adjustment for age, sex, and stage (proliferation: HR 1.44 per SD, 95% CI 1.05–1.96, p = 0.023; identity: HR 1.49 per SD, 95% CI 1.03–2.15, p = 0.033), and the proliferation module remained associated in the combined cohort (HR 1.30 per SD, 95% CI 1.00–1.68, p = 0.047); neither module reached significance in the small test set, and a proliferation-to-identity ratio did not improve performance (all p > 0.2). The composite score thus integrates a dedifferentiation-driven proliferation signal with a differentiation-linked identity background whose prognostic direction is context-dependent.

### 3.6 Single-cell localization and differentiation coupling

Across 196,204 single cells, the signature was highest in myeloid cells (mean z = 0.191), followed by fibroblasts (0.117) and thyrocytes (0.098), and was depleted in lymphoid lineages (Kruskal–Wallis p < 10⁻³⁰⁰; Figure 6A). Within the epithelial compartment, tumor thyrocytes displayed lower signature scores than adjacent-normal thyrocytes (−0.157 vs −0.068, Cohen’s d = −0.15; Figure 6B), mirroring the bulk-tissue down-regulation of THRB. The nominal cell-level test (p = 1.1 × 10⁻²¹⁹) treats cells as independent and is reported as descriptive only; at the appropriate sample level pseudobulk scores did not differ significantly between tumor and adjacent tissue (medians 0.109 vs 0.079, n = 7 tumor vs 6 adjacent-normal, Mann–Whitney p = 0.63).

**Figure 6.**
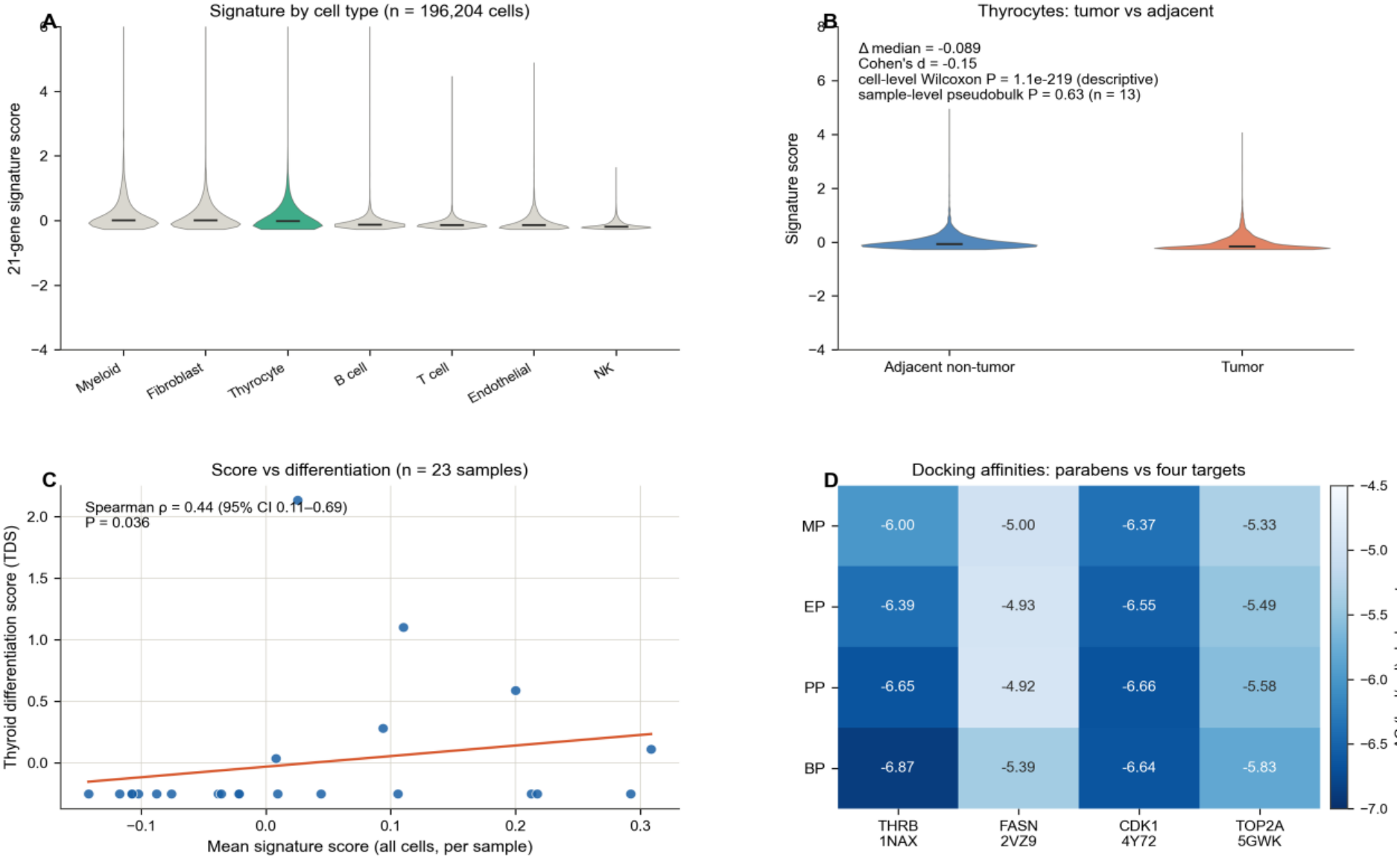
Single-cell signature localization by cell type (A); tumor versus adjacent-normal thyrocytes (B); sample-level correlation with TDS (C); docking affinity heatmap for four parabens against THRB, CDK1, TOP2A and FASN (D).

The opposite direction of these sample-level medians is a cell-type-composition effect: tumor biopsies carry a higher epithelial fraction, so the sample mean is pulled toward the proliferation-high compartment, and with 13 samples the comparison is underpowered; the cell-level estimate is the more reliable readout. At sample level, signature scores correlated positively with TDS (Spearman ρ = 0.44, p = 0.036; Figure 6C), and the correlation was robust to exclusion of the single most differentiated sample (ρ = 0.46, p = 0.032), directly coupling the paraben-target-enriched program to the differentiation state of the tumor. THRB, MCCC2, CALM2, TIMP1, HMGB1, and FASN were significantly thyrocyte-enriched (FDR ≈ 0). Cell-type scores, per-sample coupling and gene-level localization statistics are given in Supplementary Tables S7–S9. The differentiation coupling was not a proliferation-proxy artefact: the proliferation-module score alone did not correlate with TDS across samples (ρ = 0.04, p = 0.87), the identity module showed the expected association (ρ = 0.47, p = 0.023), and the signature–TDS correlation persisted after adjustment for the proliferation module (partial ρ = 0.55, p = 0.007; Supplementary Table S22).

### 3.7 Molecular docking

All four parabens docked into the T3-binding pocket of THRB with favorable affinities, and binding strength showed a small, monotonic increase with alkyl chain length: methylparaben −6.00, ethylparaben −6.39, propylparaben −6.65, and butylparaben −6.87 kcal/mol (Figure 6D, Table 2); these 0.2–0.4 kcal/mol increments lie within the nominal noise of the Vina scoring function and are therefore treated as a qualitative trend. Binding to the ATP pocket of CDK1 was comparable (−6.37 to −6.66 kcal/mol), whereas TOP2A and FASN showed weaker affinities (full affinity matrix: Supplementary Table S10). This qualitative chain-length ordering is consistent with the established structure–activity relationship of paraben estrogenicity (Byford et al., 2002; Okubo et al., 2001; Routledge et al., 1998), suggesting that longer-chain parabens may more effectively compete with T3 for THRB. Within the transport proteins, the four parabens docked into both thyroxine sites of thyroxine-binding globulin (PDB 2CEO) at −5.19 to −5.72 kcal/mol, weaker than thyroxine (−7.04 to −7.16 kcal/mol) and with the same chain-length ordering, consistent with weak competition at the carrier site; re-docking of thyroxine validated the TBG protocol (RMSD 1.01–1.06 Å; Supplementary Table S24). The transthyretin protocol (PDB 2ROX) failed re-docking validation (thyroxine RMSD > 2 Å) and is therefore reported descriptively only (parabens −3.98 to −4.31 kcal/mol versus thyroxine −4.98 to −4.99 kcal/mol).

**Table 2.** Molecular docking affinities (kcal/mol, best pose) of four parabens against hub proteins.

| Ligand | THRB (1NAX) | CDK1 (4Y72) | TOP2A (5GWK) | FASN (2VZ9) |
|---|---|---|---|---|
| methylparaben | −6.00 | −6.37 | −5.33 | −5.00 |
| ethylparaben | −6.39 | −6.55 | −5.49 | −4.93 |
| propylparaben | −6.65 | −6.66 | −5.58 | −4.92 |
| butylparaben | −6.87 | −6.64 | −5.83 | −5.39 |

### 3.8 Multi-layer validation of the structural and exposure findings

Four complementary validation layers were added (Figure 7). First, re-docking of the co-crystallized THRB ligand IH5 reproduced the crystallographic pose with a heavy-atom RMSD of 0.687 Å (well below the 2 Å acceptance threshold), and the endogenous hormone T3 docked at −9.69 kcal/mol—approximately 2.8–3.7 kcal/mol stronger than the parabens (Figure 7A), confirming that the protocol recovers native-like binding and that parabens behave as weak, competitive ligands (Supplementary Table S11). Second, experimental ToxCast/Tox21 screening data (Judson et al., 2010; Richard et al., 2016) independently corroborated the computational chain-length trend: propylparaben was active in a human TRβ transactivation assay (ATG_hTRb_XSP2; AC50 = 100 µM), butylparaben inhibited thyroxine binding to TBG (AC50 = 41.7 µM) (Eytcheson et al., 2024), and butyl- and propylparaben bound the thyroid-hormone distributor transthyretin with the lowest (i.e., most potent) AC50 values of all tested thyroid endpoints (2.26 and 5.01 µM, respectively; Figure 7D; Supplementary Table S12), consistent with direct spectroscopic and molecular-dynamics evidence of paraben–transthyretin binding (Li et al., 2025). In estrogen-reporter assays, potency increased with chain length (e.g., ACEA_ER_80hr AC50: ethyl 10.9 > propyl 2.70 > butyl 1.91 µM; methylparaben inactive), consistent with the docking trend (Figure 7B; Supplementary Table S13); butylparaben was active in 105 endocrine assays versus only 8 for methylparaben. Third, in 11,966 NHANES adults (1,163 self-reported thyroid problems, 2005–2018), survey-weighted logistic regression showed no significant association between urinary paraben concentrations and thyroid problems in either the overall population or women (all FDR ≥ 0.49; e.g., Model 2, overall: methylparaben OR 1.06 per log10-unit, 95% CI 0.93–1.21; butylparaben OR 1.03, 0.91–1.18; Figure 7C; Supplementary Table S14); weighted-quartile analyses were likewise null (Supplementary Table S15). Fourth, acute isopropylparaben exposure in MCF7 cells (GSE309098, TempO-Seq, 6 h) did not activate the tumor-like signature program: at 1 and 100 µM no hub gene changed significantly, and at the supra-physiological 500 µM dose the signature score decreased (p = 0.010; Figure 7E), with 9 of 21 hub genes altered at FDR < 0.05 in a direction opposite to tumors—proliferation-module genes were down-regulated (CENPF −0.92, CCNA2 −0.67, KIF11 −0.60, TOP2A −0.58, CDK1 −0.52 log2FC) while THRB was up-regulated (+0.96 log2FC, FDR = 0.006; Figure 7F; Supplementary Table S16). Thus the transcriptional response to acute high-dose paraben exposure is cytostatic rather than tumor-promoting, and does not mimic the chronic, low-dose exposure scenario modeled in this study. Mixture effects were assessed by weighted-quantile-sum (WQS) regression (four parabens, quartile binning, positive constraint, 100 bootstrap steps, 60/40 train–validation split; survey weights are not supported by the WQS estimator), and non-linear dose–response was assessed by survey-weighted restricted cubic splines (natural splines, df = 3) for methylparaben and butylparaben with joint term tests (regTermTest). Mixture and dose–response analyses corroborated the population-level null: the WQS mixture index was not associated with thyroid problems (OR 0.977 per quartile increment, p = 0.60), and survey-weighted restricted cubic splines showed no non-linear dose–response for methylparaben or butylparaben (joint spline p = 0.894 and 0.888; Supplementary Table S20). PBPK-anchored conversion of urinary concentrations to estimated free-plasma levels yielded margins of exposure above 10³ for all thyroid-relevant assays even at the 95th exposure percentile—minimum MoE of approximately 1.1 × 10³ for estrogen-reporter activity and 1.3 × 10³ for butylparaben binding to transthyretin (Supplementary Table S19)—orders of magnitude above typical U.S. exposure levels (Calafat et al., 2010).

**Figure 7.**
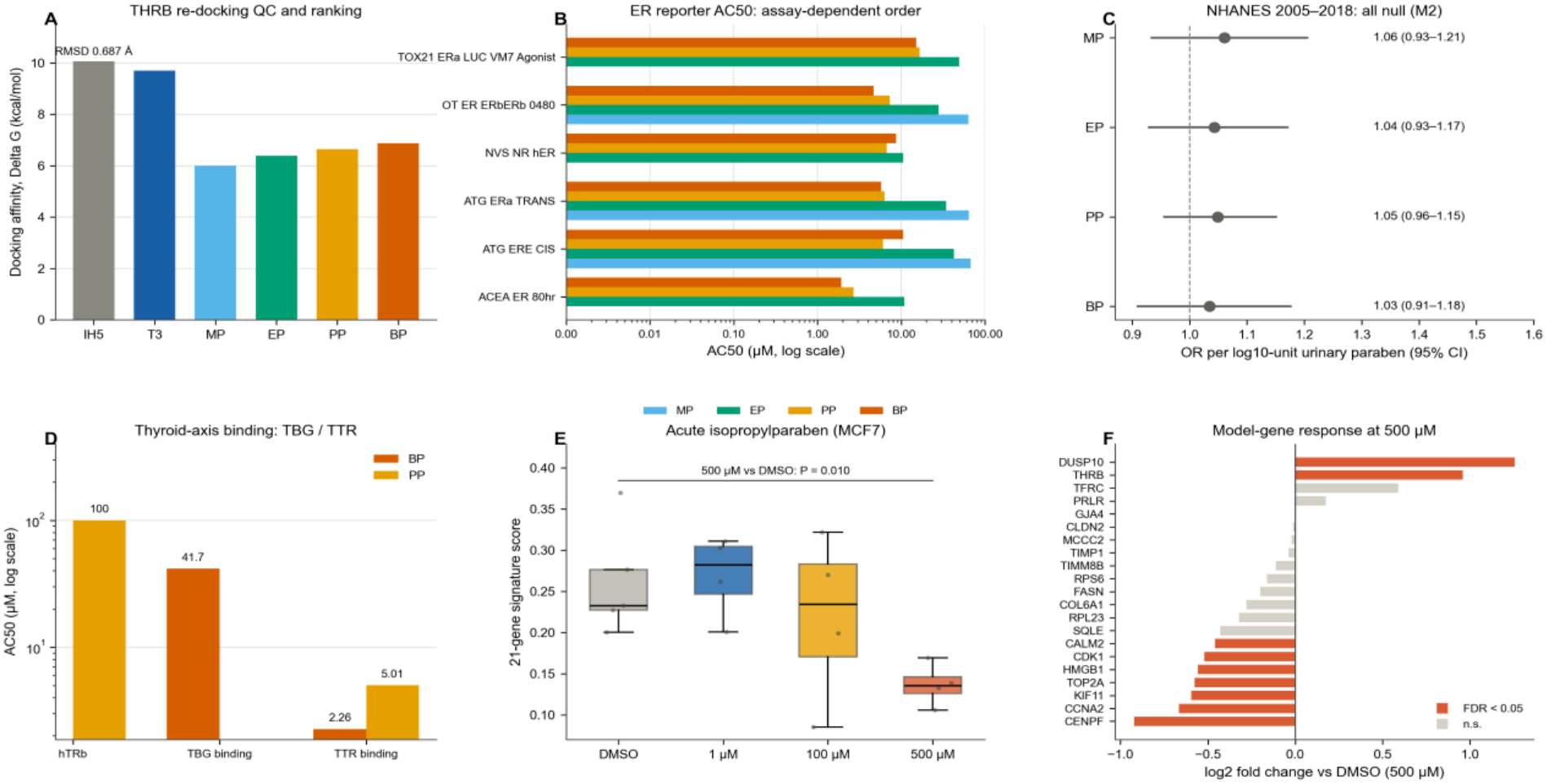
Multi-layer validation. (A) THRB docking affinities of the co-crystallized ligand IH5 and T3 (controls) versus the four parabens; re-docking RMSD 0.687 Å. (B) ToxCast estrogen-pathway AC50 values showing an assay-dependent potency order (log scale). (C) Survey-weighted odds ratios for self-reported thyroid problems per log10-unit urinary paraben in NHANES 2005–2018 (Model 2, overall). (D) ToxCast thyroid-axis activity: propylparaben at human TRβ, butylparaben at TBG, and propyl-/butylparaben at transthyretin (AC50, µM). (E) 21-gene signature scores in MCF7 cells after 6-h isopropylparaben exposure at 1/100/500 µM versus plate-matched DMSO controls (GSE309098). (F) log2 fold-changes of the 21 signature genes at 500 µM; red bars, FDR < 0.05.

### 3.9 Orthogonal robustness analyses

Several orthogonal robustness checks corroborate the signature and the transport-protein mechanism (Figure 8; Supplementary Tables S25–S34). Network proximity analysis placed the 21 signature genes closer to the paraben targetome than 1,000 degree-matched random sets (mean distance 1.05 versus 1.19, z = −2.02, empirical p = 0.039), indicating non-random co-localization within the target neighbourhood (Supplementary Table S25). The score was also associated with overall survival (HR 2.06 per SD, 95% CI 1.48–2.87, p = 1.8 × 10⁻⁵) and disease-specific survival (HR 2.44 per SD, 95% CI 1.53–3.89, p = 1.8 × 10⁻⁴), with the caveat that these endpoints are event-poor (16 and 7 events); Schoenfeld tests supported proportional hazards for the PFI model (global p = 0.545; the age-specific p = 0.003 refers to the Table 3 stage coding), and a log-time interaction was null (p = 0.754), indicating a time-stable effect (Supplementary Table S26). The association was independent of BRAF V600E status: the score was lower in V600E-positive tumors (median 1.43 versus 2.78, p = 1.7 × 10⁻¹³) but prognostic in both strata (V600E-positive HR 2.30 per SD, p = 1.4 × 10⁻¹⁵; wild-type HR 2.95 per SD, p = 3.0 × 10⁻⁹; interaction p = 0.773; Supplementary Table S27). At the protein layer, TCGA RPPA data covered 5 of the 21 genes; FASN, TFRC and RPS6 abundance was associated with PFI in univariable models, and the risk score remained dominant in a joint model (HR 2.73 per SD, p = 1.2 × 10⁻²¹) with CDK1 and FASN protein independently associated (Supplementary Table S28). Immune and stromal composition did not confound the signature: MCP-counter scores correlated only weakly with the risk score (|ρ| ≤ 0.18), and the score remained dominant after adjustment for all ten cell-population scores plus clinical covariates (HR 2.95 per SD, p = 5.4 × 10⁻²⁵; Supplementary Table S29). A subset of THRB promoter-region CpGs correlated inversely with THRB expression (up to ρ = −0.21, p = 8.7 × 10⁻⁷), though tumor–normal methylation differences were small (|Δβ| ≤ 0.047), indicating that methylation contributes modestly to THRB repression (Supplementary Table S30). On the exposure side, serum thyroid-hormone analysis of 3,215 NHANES adults (2007–2008 and 2011–2012) showed inverse associations of urinary parabens with total T4 for all four compounds (FDR < 0.01) and with total T3, whereas free T4 and TSH were essentially unchanged—matching the pattern expected from transport-protein interference (reduced carrier-bound hormone without pituitary feedback) rather than primary hormone deficiency (Supplementary Table S31). A formal chain-length-weighted exposure score (individual log10 concentrations weighted by alkyl-chain carbons) was inversely associated with total T4 (β = −0.340 per score unit, p = 1.4 × 10⁻⁵) and total T3 (β = −3.10, p = 0.006), statistically supporting the chain-length gradient; the total-T4 associations persisted in female-only models (all four compounds, q < 0.02), and dilution-adjustment sensitivity in the 2007–2008 subsample gave virtually identical estimates under specific-gravity and creatinine correction (Supplementary Table S35). Post-hoc power analysis showed that the outcome analysis was powered to detect odds ratios of 1.09–1.14 per log10-unit at 80% power, and E-values for the null associations were modest (point estimates 1.21–1.31; upper limits 1.64–1.71; Supplementary Table S32). Expanding the CTD targetome with curated ChEMBL bioactivity records (333 records across the four parabens) added 71 genes to a 552-gene union, leaving the 21-gene signature unchanged (Supplementary Table S34). A PROBAST self-assessment of the signature (Wolff et al., 2019) is provided in Supplementary Table S33.

**Table 3.** Multivariable Cox regression for PFI (n = 504).

| Variable | HR | 95% CI | P value |
|---|---|---|---|
| Risk score (per unit) | 1.29 | 1.24–1.35 | 2.0 × 10<sup>−29</sup> |
| Age (per year) | 1.01 | 0.99–1.04 | 0.230 |
| Sex (male vs female) | 1.13 | 0.59–2.18 | 0.699 |
| Stage (advanced vs early) | 1.26 | 0.59–2.68 | 0.557 |

**Figure 8.**
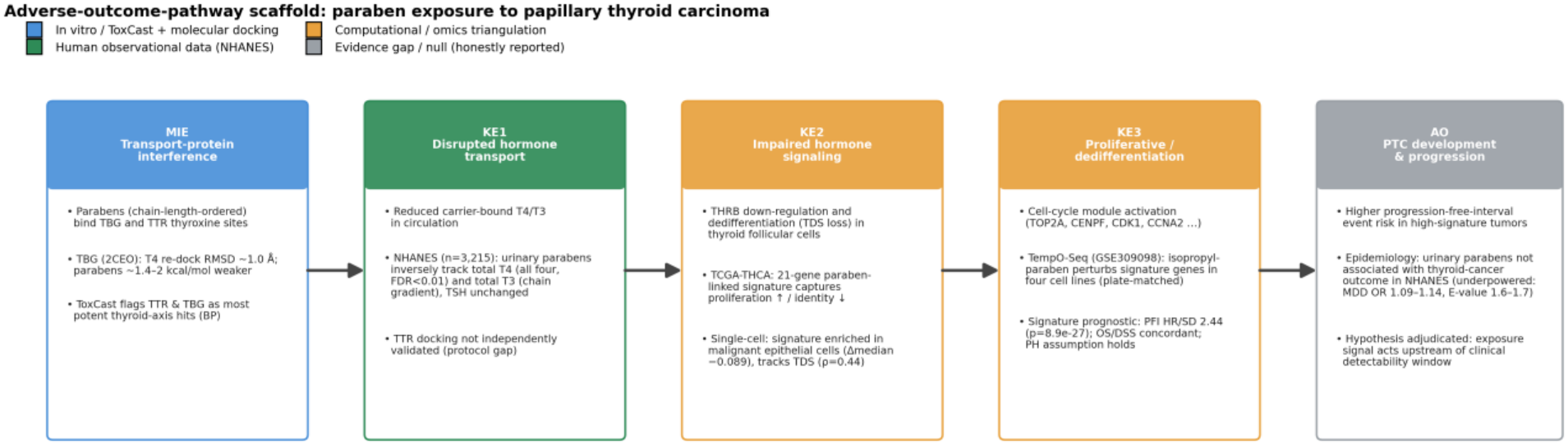
Adverse-outcome-pathway scaffold linking paraben exposure to PTC. Boxes depict the molecular initiating event (MIE: transport-protein interference), key events (KE1: disrupted hormone transport; KE2: impaired hormone signaling; KE3: proliferative/dedifferentiated phenotype) and the adverse outcome (PTC development and progression), color-coded by evidence type (in vitro/ToxCast plus molecular docking; human observational data from NHANES; computational/omics triangulation; and evidence gaps reported honestly).

## 4. Discussion

### 4.1 Principal findings

To our knowledge, this is the first study to systematically connect paraben exposure to papillary thyroid carcinoma through an integrated network-toxicology and machine-learning framework, extending to the thyroid gland a design recently applied to parabens and breast cancer (Ji et al., 2026). Three convergent lines of evidence emerge. First, paraben-interacting genes are not randomly distributed across the genome but concentrate on thyroid hormone signaling, estrogen signaling, and proliferation control—the three axes most relevant to PTC biology. Second, the resulting 21-gene signature is anchored by THRB, the dominant thyroid hormone receptor in the gland, whose down-regulation we confirmed in external PTC data and whose loss is a recognized driver of thyroid tumor dedifferentiation (Bolf et al., 2020; Davidson et al., 2021; Cancer Genome Atlas Research Network, 2014). Third, molecular docking and experimental screening data converge on the thyroid-hormone axis, with the strongest empirical support for interference with the hormone transport proteins transthyretin (TTR) and thyroxine-binding globulin (TBG), and a computationally nominated, chain-length-ordered interaction with THRB itself.

### 4.2 Comparison with prior evidence

Our findings sit within a small but growing literature. The most directly relevant prior study is the Wuhan case–control analysis of Wu et al. (2022), which reported increased odds of thyroid cancer (and a non-significant elevation for benign nodules) with higher urinary paraben concentrations in Chinese adults—positive epidemiological evidence that our cross-sectional NHANES analysis of self-reported thyroid problems could not reproduce. The discrepancy is plausibly explained by design: a clinic-based case–control study with diagnosed outcomes has greater contrast and specificity than a population survey relying on a single spot urine and a non-specific, self-reported endpoint. Zheng et al. (2025) independently linked exposure to pharmaceuticals-and-personal-care-product chemicals, including parabens, to thyroid nodules and altered thyroid homeostasis, supporting biological plausibility at the level of glandular function rather than cancer. On the mechanistic side, Liang et al. (2023) demonstrated estrogen-receptor- and steroid-hormone-related disruption by parabens across multi-level assays, corroborating the estrogen axis of our network, while Li et al. (2025) provided direct biophysical evidence that parabens bind transthyretin—the very endpoint at which ToxCast records the greatest potency in our analysis. Importantly, a recent reporter study of phenolic ingredients found that unhalogenated butylparaben did not antagonize thyroid-receptor signaling at concentrations up to 25 µM and even modestly enhanced T3 activity (Weiss et al., 2026); direct THRB antagonism, although nominated by our docking and by ToxCast transactivation data, can therefore not be assumed and is framed here as a candidate mechanism requiring experimental testing. Finally, relative to the analogous paraben–breast cancer analysis of Ji et al. (2026), our study contributes thyroid-specific exposure biology (TTR/TBG transport, THRB identity loss), external transcriptomic and single-cell validation, and explicit dose–potency triangulation. Low-contrast epidemiology appears to be the rule for endocrine disruptors and thyroid cancer: in a Connecticut case–control study, urinary organophosphate flame-retardant metabolites likewise showed no association with papillary thyroid cancer (Deziel et al., 2018), which tempers the expectation that any single EDC class will show strong case–control contrast in spot-urine designs. Differences in iodine nutrition and regional exposure patterns between Chinese and U.S. populations are further candidate explanations for the divergent paraben findings of Wu et al. (2022) and the present analysis.

### 4.3 Mechanistic synthesis: an adverse-outcome-pathway framing

The bipartite composition of the signature is biologically coherent. The proliferation module (CENPF, TOP2A, CCNA2, KIF11, CDK1) is the engine of the well-known proliferation signal in poorly differentiated thyroid tumors (Qu et al., 2024; Xing, 2007): it rose monotonically from normal thyroid through PTC to ATC in GSE33630 (p = 1.0 × 10⁻¹⁰), carried the most robust covariate-adjusted prognostic signal of the two modules in TCGA-THCA, and the full signature discriminated ATC from normal tissue with an AUC of 0.978. The counterweight is the thyroid-identity module (THRB, MCCC2, FASN, SQLE, CALM2), which is thyrocyte-enriched, depleted in PTC relative to matched normal tissue, and positively coupled to TDS. Its prognostic behavior was context-dependent—associated with outcome in the training but not the test partition— which cautions against over-interpreting either module in isolation and explains why the composite score behaves differently across bulk, single-cell, and perturbation layers: loss of the identity module and gain of the proliferation module both move tumors toward the high-risk state, but they are not interchangeable markers.

The single-cell finding that the signature is most prominent in myeloid cells and fibroblasts adds a microenvironmental dimension (Pu et al., 2021; Wang et al., 2022). Paraben-target genes such as TIMP1, HMGB1, and COL6A1 are established stromal and inflammatory effectors (Chai et al., 2019; Mu et al., 2026); their prominence suggests that paraben-associated tumor biology may act both cell-autonomously in thyrocytes and non-autonomously through inflammatory and stromal remodeling, consistent with the enrichment of IL-4/IL-13- and TNF-centered pathways.

Hypothesis adjudication. In adverse-outcome-pathway terms, the two candidate molecular initiating events posed in the Introduction can now be weighed. Transport-protein interference carries the strongest empirical support: ToxCast records transthyretin binding as the most potent thyroid-relevant paraben activity (AC50 2.26–5.01 µM for butyl- and propylparaben), together with inhibition of thyroxine binding to thyroxine-binding globulin at 41.7 µM (Eytcheson et al., 2024); displacement of thyroxine from its distributor proteins is an established molecular initiating event for phenolic endocrine disruptors (Weiss et al., 2009); and direct paraben–TTR binding has been confirmed spectroscopically (Li et al., 2025). Crucially, the signature’s transcriptional footprint— loss of the THRB-centered identity module coupled to dedifferentiation—is the readout expected from reduced thyroid-hormone availability. Receptor antagonism, by contrast, rests on computational nomination alone: the docking protocol is technically sound (re-docking RMSD 0.687 Å; T3 recovered as a ligand roughly 300–500-fold stronger than the parabens, a relative docking-score comparison rather than an absolute-affinity estimate), and the chain-length ordering of docked affinities parallels the established paraben estrogenicity structure–activity relationship (Byford et al., 2002; Okubo et al., 2001; Routledge et al., 1998) and the ToxCast estrogen-reporter potency series. However, parabens are weak THRB ligands relative to T3, and the TRβ reporter experiments of Weiss et al. (2026)—no antagonism by unhalogenated parabens up to 25 µM, if anything a modest enhancement of T3 activity—demote receptor antagonism to a falsifiable computational nomination. Both verdicts are bounded by exposure: at the 95th population percentile, margins of exposure ≥10³ imply that even the favored transport mechanism would operate, at most, partially and chronically (Section 4.4). The decisive experiments for each verdict are listed in Table 4. Figure 8 organizes this evidence as a formal adverse-outcome-pathway scaffold linking transport-protein interference (molecular initiating event) through disrupted hormone transport and impaired thyroid signaling to dedifferentiation and, ultimately, PTC progression; the serum-hormone data populate the transport-disruption key event, whereas the outcome-level null is annotated as a genuine evidence gap.

**Table 4.**
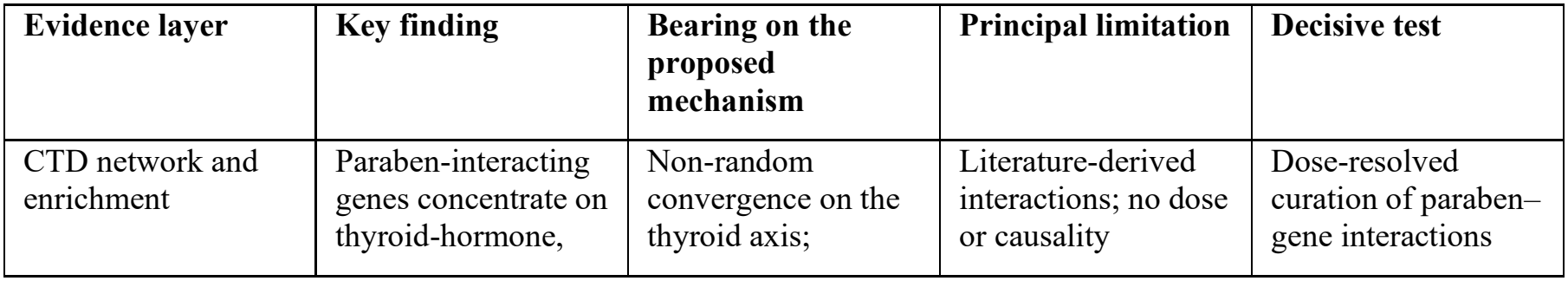
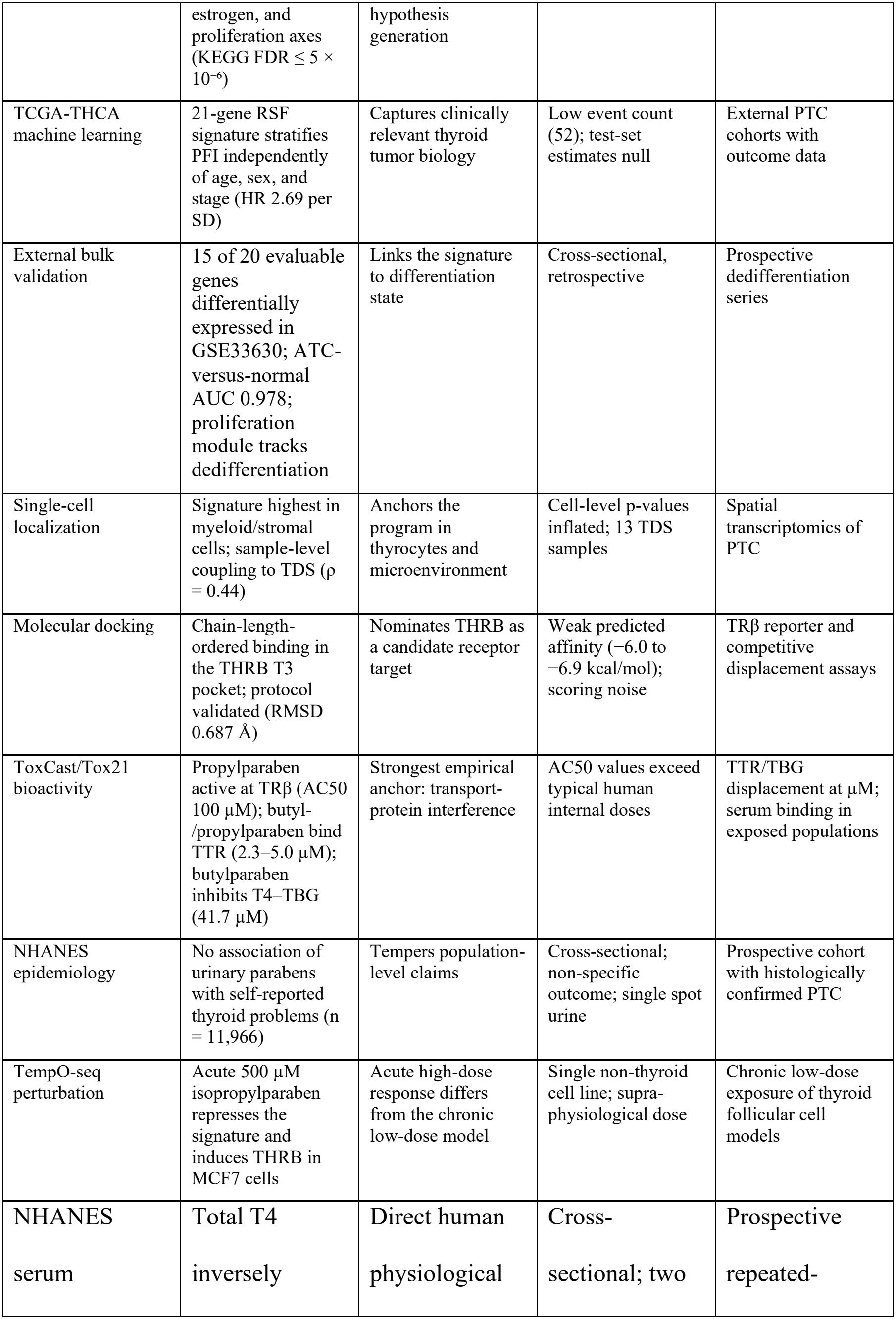
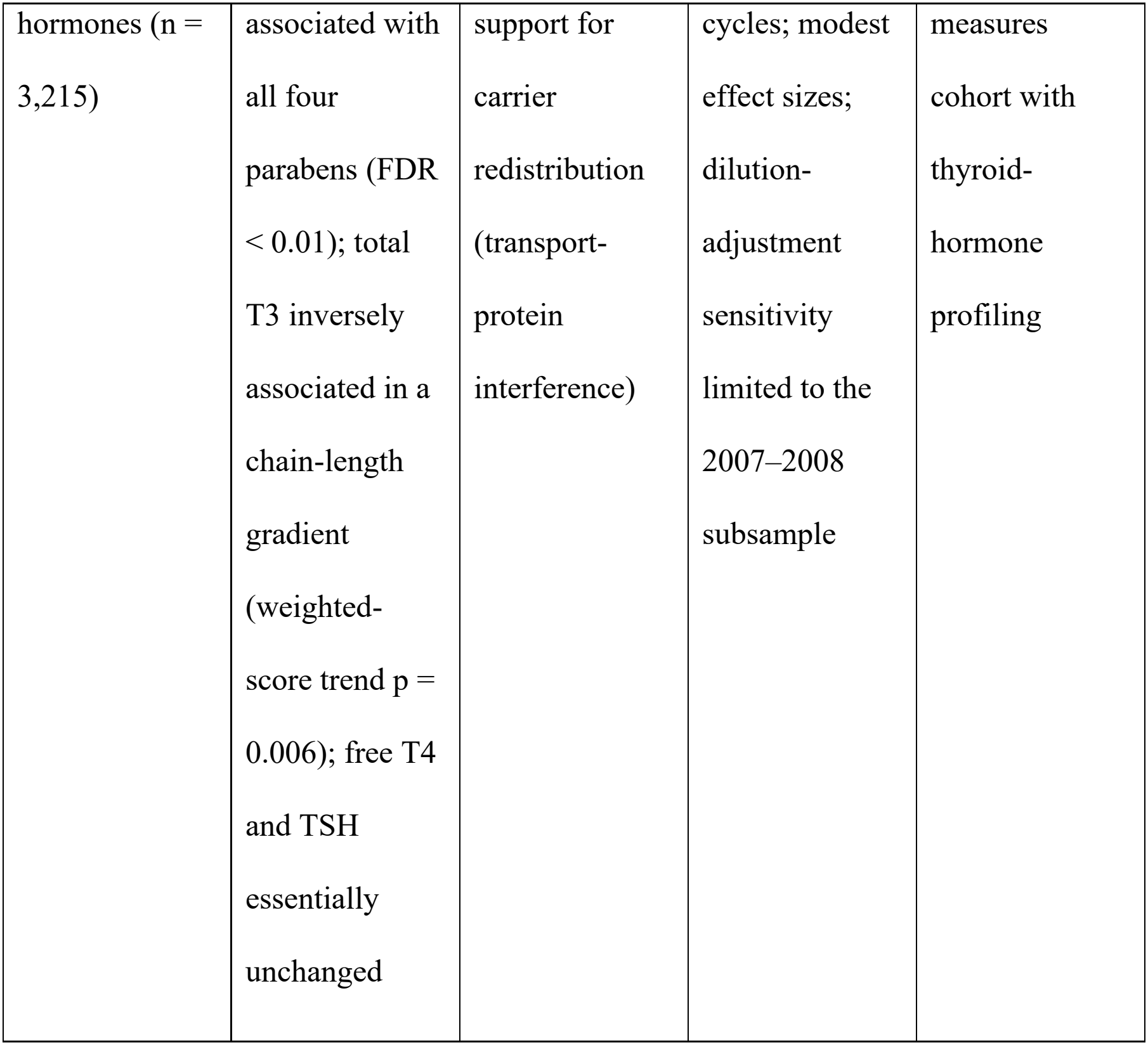
Evidence triangulation across the analytical layers, with the principal limitation of each layer and the test that would decisively confirm or refute the proposed mechanism.

Two null results bound the interpretation. The NHANES analysis found no association between urinary parabens and self-reported thyroid problems, unsurprising given the weak, near-ubiquitous exposure (little contrast between exposed and unexposed individuals), the reliance on a single spot-urine measurement to approximate chronic exposure (Koch and Calafat, 2009; Smith et al., 2012), and a non-specific outcome that conflates hypo- and hyperthyroidism with thyroid cancer; we report it transparently as a tempering of any population-level claim. Likewise, acute isopropylparaben exposure in MCF7 cells, even at 500 µM, did not induce the tumor-associated signature—if anything, proliferation-module genes were repressed and THRB was induced, a cytostatic-stress pattern at a near-cytotoxic dose. This does not refute the network model, which posits chronic, low-dose interference with thyroid hormone signaling in thyrocytes rather than acute transcriptional activation in a breast cancer cell line, but it underscores that the proposed mechanism operates on exposure timescales and in cellular contexts that current public datasets only partially capture. Table 4 summarizes the evidence triangulation and the decisive test for each layer.

### 4.4 Public-health relevance: potency versus exposure

Translating potency into risk requires comparing assay concentrations with human internal dose. PBPK-anchored conversion of NHANES urinary concentrations to estimated free-plasma concentrations shows that even the most potent thyroid-relevant activity—butylparaben binding to transthyretin (AC50 439 µg/L)—retains a margin of exposure of approximately 1.3 × 10³ under the 95th-percentile exposure scenario, and margins for TBG binding, TRβ transactivation, and estrogen-reporter activity range from 10³ to 4 × 10⁴ (Supplementary Table S19). Transport-protein interference in vivo would therefore be, at most, partial and chronic rather than complete and acute; highly exposed subgroups—frequent users of leave-on cosmetics, or individuals with impaired paraben clearance—could narrow this margin. The chain-length pattern recurrent across docking, transport-protein binding, and estrogen-reporter data nonetheless yields a regulatorily testable prediction: longer-chain parabens (propyl- and butylparaben), already restricted in some jurisdictions (European Commission, 2014), pose the greatest theoretical thyroid hazard, whereas methylparaben shows little activity in any layer. Substitution of long-chain parabens by shorter-chain or non-paraben preservatives would therefore be expected to reduce thyroid-relevant bioactivity, a prediction directly amenable to testing in product-reformulation studies.

### 4.5 Limitations and falsifiable predictions

Several limitations must be acknowledged. First, the PFI event count in TCGA-THCA is low (52 of 504 patients), which limited statistical power in the held-out test set—neither the Kaplan–Meier comparison nor the test-set multivariable Cox model (HR 1.23 per SD, p = 0.39) reached significance. Because the risk-score coefficients and the cut-off were derived from the training data, the combined-cohort estimates are in-sample statistics with optimistic bias; the signature should be regarded as validated at the transcript level but only provisionally at the outcome level. The proportional-hazards assumption was additionally violated for age (Schoenfeld p = 0.003), so adjusted effects should be read as period-averaged. Second, CTD chemical–gene interactions are literature-derived and heterogeneous in evidence type; they indicate association, not exposure-relevant dose or causality. Third, docking affinities in the −5 to −7 kcal/mol range suggest moderate rather than high-affinity binding, and the gap between ToxCast AC50 values (2–100 µM) and typical urinary paraben concentrations means competitive interference at environmentally relevant internal doses remains to be demonstrated. Fourth, the epidemiological analysis is cross-sectional and based on self-reported thyroid problems; prospective cohorts with histologically confirmed PTC are needed. Fifth, single-cell statistics computed over individual cells are anti-conservative; our sample-level analyses are the appropriate inference level but are under-powered (13 samples with TDS measurements). Sixth, the TTR docking protocol could not be independently validated (thyroxine re-docking RMSD > 2 Å), so transthyretin binding is supported primarily by ToxCast records and spectroscopic evidence rather than by our structural modeling; dynamics-based affinity estimation (molecular dynamics, MM-PBSA) was not feasible within the static docking framework and is deferred to future work. Seventh, CPTAC has no papillary-thyroid-carcinoma proteome cohort, so protein-layer evidence rests on RPPA coverage of 5 of the 21 signature genes. Eighth, the serum-hormone analysis is restricted to two cycles and, like the outcome analysis, is cross-sectional; the inverse total-T4/T3 associations with unchanged TSH are consistent with, but do not prove, transport-protein interference. These limitations define falsifiable predictions: (i) chronic, low-micromolar exposure of thyroid follicular cell models to propyl- or butylparaben should reduce identity-module expression (THRB, FASN, SQLE) before any proliferative response emerges; (ii) parabens should displace thyroxine from TTR in competitive-binding assays at low-micromolar concentrations with the order butyl > propyl >> methyl; (iii) TRβ reporter assays should show no antagonism by unhalogenated parabens below 25 µM (Weiss et al., 2026), such that in-vivo thyroid disruption, if confirmed, would operate through transport proteins rather than the receptor; and (iv) prospective cohorts should show stronger associations for long-chain than for short-chain paraben biomarkers.

## 5. Conclusions

Paraben-interacting genes converge on thyroid-hormone transport and signaling, estrogen signaling, and proliferation control in PTC. A machine-learning-derived 21-gene signature—including THRB and a CENPF/TOP2A proliferation module—stratifies progression-free survival independently of clinical covariates, validates externally at the transcript level, localizes to thyrocytes and the tumor microenvironment, and couples to tumor differentiation. The signature’s prognostic effect is robust across survival endpoints, BRAF V600E strata, protein-layer and immune-composition adjustment, and network-proximity testing; in NHANES serum analyses, higher paraben exposure was associated with lower total T4 and T3 while free T4 and TSH were unchanged, a physiological pattern consistent with transport-protein interference. Among candidate molecular initiating events, interference with the thyroid-hormone transport proteins TTR and TBG carries the strongest experimental support, whereas direct THRB antagonism is computationally nominated and awaits experimental testing. The chain-length-ordered activity pattern offers a regulatorily actionable, falsifiable hypothesis for prioritizing paraben risk assessment.

## Data Availability

All datasets analyzed are publicly available (TCGA-THCA/UCSC Xena, GEO, CTD, STRING, cBioPortal, ChEMBL, NHANES, RCSB PDB, ToxCast/Tox21). The complete analysis code is openly archived on Zenodo (DOI: 10.5281/zenodo.24809286, version v6: 10.5281/zenodo.24830415).

https://doi.org/10.5281/zenodo.24809286

## Declarations

Data availability. All datasets analyzed in this study are publicly available: TCGA-THCA (UCSC Xena, https://xenabrowser.net); GSE33630, GSE151179, GSE184362 and GSE309098 (NCBI Gene Expression Omnibus); the Comparative Toxicogenomics Database (http://ctdbase.org); STRING (https://string-db.org); cBioPortal (BRAF mutation calls and RPPA data, https://www.cbioportal.org); ChEMBL (https://www.ebi.ac.uk/chembl); NHANES serum thyroid-hormone laboratory files (THYROD); RCSB PDB (accessions 1NAX, 4Y72, 5GWK, 2VZ9, 2CEO, 2ROX); PubChem BioAssay (ToxCast/Tox21 records); and NHANES (https://wwwn.cdc.gov/nchs/nhanes/). The complete analysis code is openly available at Zenodo (DOI: 10.5281/zenodo.24809286, https://doi.org/10.5281/zenodo.24809286). Module-level statistics and the complete STRING enrichment output are provided in Supplementary Tables S17 and S18, respectively.

## Author contributions (CRediT)

Dong Cui: Conceptualization, Data curation, Formal analysis, Methodology, Writing – original draft. Xiang-Yu Ma: Data curation, Investigation, Validation, Writing – review & editing. Jing-Bin Zhang: Investigation, Validation, Visualization. Yuan Kong: Investigation, Resources, Validation. Hao Yu: Conceptualization, Supervision, Project administration, Writing – review & editing.

## Ethics approval

This study used only publicly available, de-identified datasets (TCGA, GEO, NHANES). NHANES protocols were approved by the NCHS Ethics Review Board with written informed consent obtained from all participants; no additional ethics approval was required for this secondary analysis.

## Declaration of generative AI and AI-assisted technologies in the writing process

During the preparation of this work the authors used Kimi (Moonshot AI) in order to improve language and readability. After using this tool, the authors reviewed and edited the content as needed and take full responsibility for the content of the publication.

## Consent for publication

Not applicable.

---

**Supplementary Figure S1.** Competitive checks of the 454-gene candidate set. (A) Genome-wide univariate Cox score-test p-value distributions for paraben-target genes versus background; (B) outcome-free 454-gene z-mean score hazard ratios for PFI in train, test, and combined cohorts; (C) permutation null of score p-values from 1,000 random 454-gene sets, with the real set marked.

