## Supplementary figures and images for "Transport-protein interference as the leading candidate mechanism linking paraben exposure to papillary thyroid carcinoma"

### Supplemental Figure S1

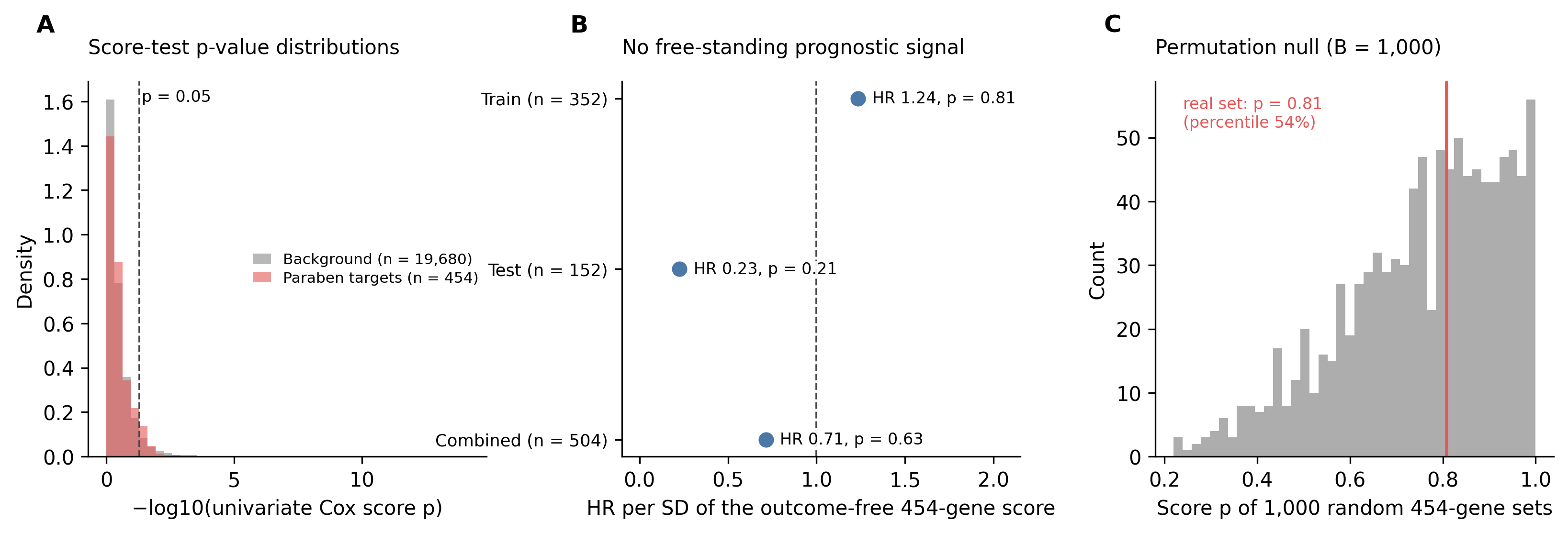
